# Region-Specific [^18^F]PBR06 TSPO PET Signal in Multiple System Atrophy Is Associated with Clinical Severity and Brain Atrophy

**DOI:** 10.64898/2026.12.22.26371272

**Authors:** Diego Rodriguez, Steven Cicero, Alain Ndayisaba, Nicolas Horan, Hong Pan, Eero Rissanen, Shipra Dubey, Geoffrey S. Young, Jisoo Kim, Ashlan Willett, Ariana Pitaro, Daniel El Kodsi, Howard L. Weiner, Vikram Khurana, Tarun Singhal

**Affiliations:** Division of Movement Disorders, Department of Neurology, Mass General Brigham, Brigham and Women’s Hospital and Harvard Medical School, Boston, MA 02115; Ann Romney Center for Neurologic Diseases, MSA Center of Excellence, P+A+MSA Clinic and MyTrial-MSA Program, Brigham and Women’s Hospital, Boston, MA 02115; Harvard Biomarkers Study 2.0, Brigham and Women’s Hospital and Harvard Medical School, Boston, MA 02115; PET Imaging Program in Neurologic Diseases, Ann Romney Center for Neurologic Diseases, Department of Neurology, Brigham and Women’s Hospital and Harvard Medical School, Boston, MA 02115; Division of Nuclear Medicine and Molecular Imaging, Department of Radiology, Mass General Brigham, Brigham and Women’s Hospital and Harvard Medical School, Boston, MA 02115; Department of Radiology, Mass General Brigham, Brigham and Women’s Hospital and Harvard Medical School, Boston, MA 02115; Division of Neuroimmunology, Department of Neurology, Mass General Brigham, Brigham and Women’s Hospital and Harvard Medical School, Boston, MA 02115

## Abstract

**Background:** Multiple system atrophy (MSA) is a rapidly progressive α-synucleinopathy with limited biomarkers. Neuroinflammation is implicated in MSA pathogenesis. Positron emission tomography (PET) targeting the 18-kDa translocator protein (TSPO) with [¹⁸F]PBR06 offers a noninvasive measure of glial-associated TSPO signal.

**Objective:** To evaluate whether [¹⁸F]PBR06 detects region-specific increases in MSA and whether these measures relate to disease severity, brain atrophy, and clinical outcomes.

**Methods:** Eighteen patients with MSA (6 MSA-P, 12 MSA-C) and nine controls underwent [^18^F]PBR06 PET. Summed 60–90 min PET images were co-registered to brain MRI, and globally normalized standardized uptake value ratios (SUVRs) were compared across groups. Whole-brain voxel-wise PET analysis and MRI volumetry were performed. Disease severity was assessed using the Unified MSA Rating Scale (UMSARS).

**Results:** MSA participants demonstrated higher SUVRs in the putamen (+14.1%, p = 0.01), pallidum (+12.6%, p = 0.007), and cerebellar white matter (CWM, +9.4%, p = 0.03). Putaminal uptake correlated with UMSARS total score (ρ = 0.56, p = 0.03). MRI volumes normalized to total brain volume revealed disproportionate atrophy in high-TSPO regions, including putamen (–17.4%) and CWM (–18.8%; both FDR-adjusted p < 0.05). CWM SUVRs correlated negatively with pontine volume (ρ = –0.60, p = 0.04). Higher baseline putaminal signal trended toward shorter survival in Cox (hazard ratio 1.86 per 0.1 SUVR, p = 0.06) and median-split Kaplan–Meier analyses (log-rank p = 0.051).

**Conclusion:** [^18^F]PBR06 PET detects region-specific increases in TSPO signal that are associated with clinical severity and brain atrophy in MSA, with a trend toward shorter survival.

## Introduction

Multiple system atrophy (MSA) is a rapidly progressive α-synucleinopathy characterized by autonomic failure, parkinsonism, and cerebellar ataxia, presenting clinically as parkinsonian (MSA-P) or cerebellar (MSA-C) subtypes^1–3^. Early in the disease course, overlapping features with other atypical parkinsonian syndromes and late-onset cerebellar ataxias can lead to diagnostic uncertainty^4,5^. Pathologically, MSA is defined by the accumulation of misfolded α-synuclein within oligodendroglial cytoplasmic inclusions, accompanied by neuronal loss and gliosis in striatonigral and olivopontocerebellar systems^6^. However, this multifocal pattern of degeneration is difficult to capture *in vivo*, and characteristic MRI findings often appear only in later disease stages^4^. Biomarkers for early detection have emerged, including assays such as α-synuclein seed amplification and neurofilament light chain^7–9^. Although these tools offer valuable biological insights, they provide limited information on the spatial distribution of pathology and disease progression. Biomarkers that capture the topography of neuropathology and enable quantitative longitudinal monitoring represent a critical unmet need in MSA^10^.

Microgliosis and reactive astrogliosis are increasingly recognized as important contributors to MSA pathology^3^, with preclinical models and postmortem studies consistently demonstrating glial involvement in regions affected by oligodendroglial α-synuclein pathology, together with broader innate and adaptive immune engagement^11–15^. These observations align with growing evidence across neurodegenerative diseases that neuroinflammation is not merely a secondary response but may actively contribute to disease progression. The 18-kDa translocator protein (TSPO), located on the outer mitochondrial membrane and implicated in cholesterol transport and neurosteroid synthesis, is constitutively expressed in microglia and astrocytes, and has become a widely studied in vivo marker of glial involvement in neurodegenerative conditions^16–18^. Increased regional glial density in neurodegenerative processes can be quantified using TSPO ligands, positioning TSPO PET as a spatially resolved complement to α-synuclein-based assays.

First-generation TSPO ligands were limited by nonspecific binding and low signal-to-noise ratio. Second-generation ligands, including [¹⁸F]PBR06 and [¹¹C]PBR28, offer improved affinity, kinetics, and reproducibility, and have been studied in multiple sclerosis and several neurodegenerative disorders^19–23^. In MSA, [¹¹C]PBR28 PET has identified disease-relevant regional abnormalities^24^. The fluorine-18 label of [¹⁸F]PBR06 offers a longer half-life and broader distribution than carbon-11 tracers, favoring clinical translation.

In this study, we evaluated [¹⁸F]PBR06 PET in MSA and its relationship with disease severity, brain atrophy, and survival, to assess its utility as a biomarker for diagnosis, disease monitoring, and prognostication.

## Methods

### Participant recruitment

Participants were recruited from the outpatient neurology clinic at the Parkinsonism, Ataxia, and Multiple System Atrophy (P+A+MSA) Clinic, part of the nationally accredited MSA Center of Excellence at Brigham and Women’s Hospital, and evaluated within the Harvard Biomarkers Study and MyTrial programs for Neurodegenerative Movement Disorders^25^. The clinical diagnosis of possible or probable MSA was determined by a neurologist specialized in movement disorders according to the 2008 Gilman criteria for MSA^2^ and evaluated using the Unified Multiple System Atrophy Rating Scale (UMSARS) and Brief Ataxia Rating Scale (BARS). Clinical evaluations were conducted by the treating physician, and the clinical course and diagnostic criteria were confirmed by chart review of the subject records. The median time interval between formal clinical assessment and PET scanning was 25 days. Three subjects did not complete the UMSARS and two did not complete the BARS evaluation and were excluded from disease severity analyses.

### Ethics approval and patient consent

The study was approved by the Institutional Review Board (IRB #2016P002373) and Radioactive Drug Research Committee at Brigham and Women’s Hospital. Written informed consent was obtained from all participants prior to any study procedures. The study is registered at ClinicalTrials.gov (NCT03033680).

### TSPO Genotyping

Prior to PET imaging, subjects underwent TSPO genotyping for the rs6971 single nucleotide polymorphism (Ala147Thr, chromosome 22q13.2) using a TaqMan assay. Only high-affinity binders (HABs; Ala/Ala homozygotes) and mixed-affinity binders (MABs; Ala/Thr heterozygotes) were included; low-affinity binders (LABs; Thr/Thr homozygotes) were excluded.

### Production of radiopharmaceuticals

[^18^F]PBR06 was produced in the Nuclear Medicine/Biomedical Imaging Research Core facility at Brigham and Women’s Hospital, as previously described^19,20^. Briefly, the compound was purified by high-pressure liquid chromatography (HPLC), sterilized via a 0.22-μm membrane filter, and dispensed in a sterile, pyrogen-free isotonic solution for intravenous administration. Radiochemical purity (RCP) exceeded 95%, as determined by HPLC, while organic solvent content was assessed using gas chromatography^19,20^.

### MRI acquisition and analysis

MRI was performed on a commercial 3T MRI scanner (Siemens Skyra, Siemens Healthineers, Erlangen, Germany) using a high-resolution acquisition protocol, as previously described^20,26^. The protocol included a 2D T1-weighted spin-echo axial series (repetition time = 611–943 ms, echo time = 7.9 ms, voxel size = 0.43 × 0.43 × 3 mm) and a 3D magnetization-prepared rapid gradient-echo (MPRAGE) sequence (voxel size = 1 mm³). Volumetric segmentation was performed using the FreeSurfer image analysis suite (v7.2), which is documented and freely available for download online (http://surfer.nmr.mgh.harvard.edu/)^27,28^. The Brainstem Substructures module was applied for automated segmentation of the pons, midbrain, medulla, and superior cerebellar peduncle (SCP)^26,29^. Segmentations were visually inspected for accuracy by a neuroradiologist using FreeView^27^. Regional volumes were normalized to total brain volume (TBV), with estimated total intracranial volume (eTIV)^30^ normalization and age adjustment in Supplementary Table 5. Volumetric analyses and PET–MRI correlations were restricted to participants with a 3T MPRAGE acquired within 180 days of the PET scan (MSA, n = 15; controls, n = 9).

### PET acquisition and analysis

Approximately 4 mCi (148 MBq) of [^18^F]PBR06 was administered as an intravenous bolus through a catheter in an arm or hand vein. Images acquired in the 60–90 min time window post-injection, in list mode on a high-resolution PET/CT scanner, were used for subsequent analyses.

Using PNEURO® 3.8/3.9 (PMOD Technologies, Zurich, Switzerland), summed 60–90 min images were co-registered to MRI and segmented into regions of interest (ROIs) with the automated anatomical labeling (AAL) template. Standardized uptake value ratios (SUVRs) were calculated by normalizing each region’s SUV60–90 to the global brain SUV60–90 and averaged across hemispheres.

[^18^F]PBR06 PET SUV images were additionally processed using SPM12 software (Wellcome Centre for Human Neuroimaging, London, UK)^31^ for voxel-wise group comparison. PET images were co-registered to each participant’s bias-corrected T1 MRI and spatially normalized to Montreal Neurological Institute (MNI) standard space via the T1-derived forward deformation field (2 mm isotropic output voxels, 4th-order B-spline interpolation), then smoothed with an 8 mm full-width at half-maximum (FWHM) isotropic Gaussian kernel. An intracranial volume mask was applied to restrict analysis to brain parenchyma. Groups were compared with a two-sample t-test in SPM, with age, sex, TSPO genotype, and injected dose as covariates. Proportional scaling to a grand mean of 50 was applied for global intensity normalization. The voxel-wise analysis was an exploratory, spatially unbiased assessment performed in the participants enrolled at that time (MSA, n = 15; controls, n = 10). Region-specific SUVR analysis in the full cohort was the primary analysis, and one control was excluded from the final cohort because of PET–MRI co-registration failure.

### Statistical analysis

The two-sided Wilcoxon–Mann–Whitney U test was used to assess group differences in SUVRs. Analysis of covariance (ANCOVA) was performed to adjust for age, sex, and TSPO genotype differences. Effect sizes were quantified using Cliff’s delta. Spearman’s rank correlation coefficients were computed to evaluate associations between regional [¹⁸F]PBR06 SUVRs and clinical/MRI metrics. Adjusted clinical correlations were computed as partial Spearman correlations controlling for age and TSPO genotype. Receiver operating characteristic (ROC) thresholds were set by the Youden index, with bootstrap 95% confidence intervals (CIs) for the area under the curve (AUC). Survival was analyzed using Kaplan–Meier estimates, log-rank tests, and Cox proportional hazards regression models. Survival was measured from PET to death, with censoring at last clinical contact. All statistical tests were two-sided, with a significance threshold of p < 0.05. To account for multiple comparisons, the Benjamini–Hochberg false discovery rate (FDR) correction was applied, including to ANCOVA p-values. Unadjusted p-values are reported for most exploratory analyses and adjusted p-values are included when significant. Sensitivity analyses are described in the Supplementary Material. This exploratory pilot study was conducted with a small sample size, without formal power calculations. Statistical analyses were performed in Python (version 3.12.1). Figures were generated using Matplotlib^32^ and GraphPad Prism (GraphPad Software, Boston, MA), with final figure aesthetics refined in Affinity Designer® (Serif®, a subsidiary of Canva, Sydney, Australia).

### Data availability

Supplementary Table 1 summarizes the clinical data and [^18^F]PBR06 SUVRs reported in this study. Additional anonymized unpublished data will be made available to investigators upon request.

## Results

### Participants and baseline demographics

This cross-sectional study included 18 participants with MSA and 9 controls. At the time of evaluation, 15 participants met criteria for probable MSA and 3 for possible MSA. The MSA cohort included 12 individuals with predominant cerebellar features (MSA-C) and 6 with a predominantly parkinsonian phenotype (MSA-P). Mean total UMSARS and BARS scores were 49.1 ± 19.6 and 15.3 ± 5.2 points, respectively. Mean disease duration since motor onset in the MSA group was 3.8 ± 2.2 years. Sex distribution and TSPO genotype did not differ between groups, although participants with MSA were older than controls (p = 0.004). Baseline demographics and clinical characteristics are summarized in Table 1, and individual-level data in Supplementary Table 1. During follow-up (median 2.7 years), 10 participants died and 6 had autopsy-confirmed MSA.

**Table 1.** Demographic and clinical characteristics of study participants.

| **Patient characteristics** | **MSA group (n = 18)** | **HC group (n = 9)** |
|---|---|---|
| Age, years<br>mean ± SD (range) | 66 ± 10 (48–82) | 45 ± 17 (25–69) |
| Sex, n<br>(female/male) | 8/10 | 3/6 |
| Diagnostic certainty, n<br>(probable/possible) | 15/3 | NA |
| Autopsy confirmation, n<br>(confirmed/unknown or alive) | 6/12 | NA |
| MSA type, n<br>(MSA-P/MSA-C) | 6/12 | NA |
| TSPO genotype, n<br>(HAB/MAB) | 11/7 | 5/4 |
| UMSARS total score at screening,<sup>*</sup><br>mean ± SD (range) | 49 ± 20 (20–86) | NA |
| UMSARS part 1 score at screening,<sup>*</sup><br>mean ± SD (range) | 24 ± 11 (7–43) | NA |
| UMSARS part 2 score at screening,<sup>*</sup><br>mean ± SD (range) | 25 ± 10 (10–43) | NA |
| BARS total score at screening,<sup>*</sup><br>mean ± SD (range) | 15 ± 5 (6.5–25) | NA |
| Disease duration since motor onset, years<br>mean ± SD (range) | 3.8 ± 2.2 (1–9) | NA |

<sup>\*</sup>Clinical scores are available for 15 (UMSARS) and 16 (BARS) subjects who completed the screening evaluation. MSA: Multiple system atrophy; HC: Healthy controls; UMSARS: Unified Multiple System Atrophy Rating Scale; BARS: Brief Ataxia Rating Scale; TSPO: Translocator protein; MAB: mixed-affinity binder; HAB: high-affinity binder; NA: not applicable; SD: standard deviation.

### Increased [^18^F]PBR06 uptake in MSA relative to controls

SPM analysis identified clusters of increased tracer uptake (p < 0.05, uncorrected) in bilateral basal ganglia, cerebellar white matter (CWM) and medial temporal lobes in MSA participants compared to controls (Fig. 1a).

**Figure 1.**
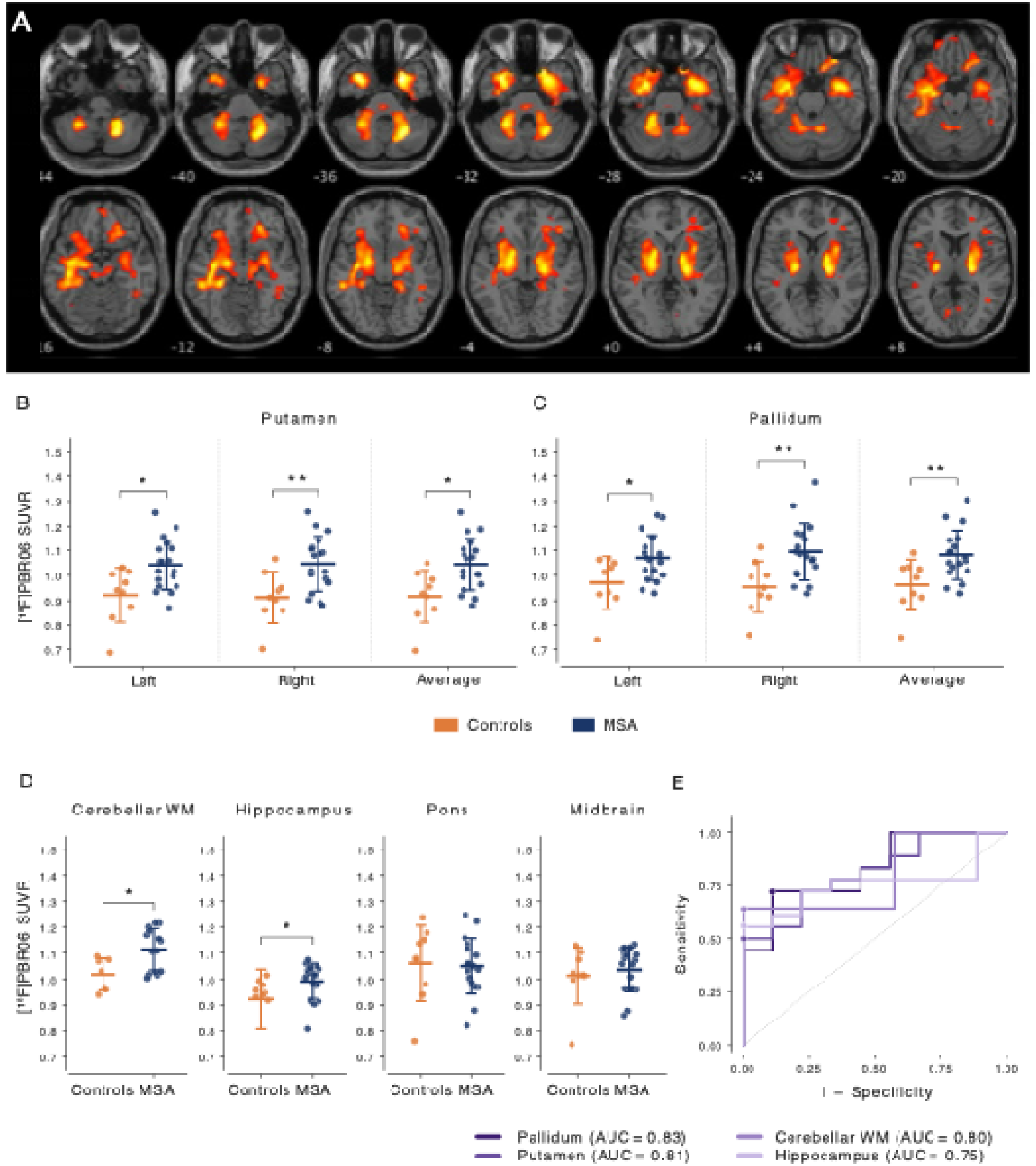
Regional [¹⁸F]PBR06 uptake in MSA compared with healthy controls. (A) Statistical parametric maps displaying clusters of increased tracer uptake in MSA participants relative to controls (p < 0.05, uncorrected), overlaid on a standard MRI template; warmer colors indicate greater SUVR elevation. (B–D) Dot plots (mean ± SD) comparing standardized uptake value ratios (SUVRs) between MSA and controls in the putamen (B), pallidum (C), and additional regions of interest including cerebellar white matter (CWM), hippocampus, pons, and midbrain (D). (E) Receiver operating characteristic (ROC) curves for discrimination between MSA and controls across key regions. *p < 0.05; **p < 0.01.

On ROI analysis, increased SUVRs were observed in the putamen (MSA: 1.05 ± 0.11 vs. controls: 0.92 ± 0.11; +14.1%; p = 0.011, Fig. 1b), pallidum (1.08 ± 0.10 vs. 0.96 ± 0.10; +12.6%; p = 0.007, Fig. 1c), and CWM (1.11 ± 0.08 vs. 1.02 ± 0.06; +9.4%; p = 0.031, Fig. 1d). These regions also exhibited large effect sizes (Cliff’s δ: putamen, 0.62; pallidum, 0.65; CWM, 0.59; Table 2). A modest increase was detected in the mean hippocampal SUVR (0.99 ± 0.07 vs. 0.92 ± 0.11; +7.6%; p = 0.037; Fig. 1d). After adjustment for age, sex, and TSPO genotype, differences remained significant in the putamen (FDR-adjusted p = 0.002), pallidum (FDR-adjusted p = 0.004), and hippocampus (FDR-adjusted p = 0.008), but not in the CWM (FDR-adjusted p = 0.15). Putaminal and pallidal increases remained significant in each of four sensitivity analyses: restricting controls to those aged ≥45 years (n = 5), excluding the control with the lowest SUVRs, restricting to probable MSA, and restricting both groups to HABs only. The hippocampal difference did not remain significant in these analyses (p = 0.08–0.32; Supplementary Table 2).

**Table 2.** Group comparison of [¹⁸**F]PBR06 SUVRs among regions of interest.**

| **Region of Interest** | **N<br>(MSA/HC)** | **U Statistic** | **p-value** | **p-value<br>(FDR-adjusted)<sup>\*</sup>** | **Cliff’s δ<sup>\*\*</sup>** |
|---|---|---|---|---|---|
| Putamen | 18/9 | 131 | 0.011 | 0.037 | 0.62 |
| Putamen (R) |  | 133 | 0.008 | 0.037 | 0.64 |
| Putamen (L) |  | 128 | 0.017 | 0.048 | 0.58 |
| Pallidum | 18/9 | 134 | 0.007 | 0.037 | 0.65 |
| Pallidum (R) |  | 138 | 0.004 | 0.037 | 0.70 |
| Pallidum (L) |  | 125 | 0.025 | 0.061 | 0.54 |
| Caudate | 18/9 | 51 | 0.12 | 0.18 | –0.37 |
| Caudate (R) |  | 74 | 0.73 | 0.78 | –0.08 |
| Caudate (L) |  | 46 | 0.07 | 0.13 | –0.43 |
| Hippocampus | 18/9 | 122 | 0.037 | 0.070 | 0.51 |
| Hippocampus (R) |  | 131 | 0.011 | 0.037 | 0.62 |
| Hippocampus (L) |  | 115 | 0.085 | 0.13 | 0.42 |
| Cerebellar white matter | 14/7 | 78 | 0.031 | 0.066 | 0.59 |
| Thalamus | 18/9 | 61 | 0.31 | 0.41 | –0.25 |
| Midbrain | 18/9 | 87 | 0.78 | 0.78 | 0.07 |
| Pons | 18/9 | 69 | 0.55 | 0.67 | –0.15 |
| PCL | 18/9 | 73 | 0.70 | 0.78 | –0.10 |

<sup>\*</sup>Adjusted p-values were calculated using the Benjamini–Hochberg FDR method. PCL: Paracentral lobule, MSA: Multiple System Atrophy, HC: Healthy Controls.
<sup>\*\*</sup>For interpretation of effect sizes, a Cliff’s δ ≥ 0.47 was considered a large effect size.

In exploratory ROC analysis, SUVRs showed good discrimination between MSA and controls across selected regions (Fig. 1e). Pallidal SUVRs showed the strongest performance (AUC = 0.83, 95% CI 0.64–0.96; optimal threshold ≈ 1.04), yielding sensitivity of 0.72 and specificity of 0.89. Similar accuracy was observed in the putamen (AUC = 0.81; threshold ≈ 1.07) and CWM (AUC = 0.80; threshold ≈ 1.11; Supplementary Table 3).

### [¹⁸F]PBR06 uptake in MSA subtypes relative to controls

MSA-P and MSA-C did not differ in age, sex, diagnostic certainty, disease duration, UMSARS, or BARS scores (all p > 0.05; Supplementary Table 4). TSPO genotype, however, was unevenly distributed: all 6 MSA-P participants were HABs, compared with 5 of 12 MSA-C participants (p = 0.04). Because genotype affects [^18^F]PBR06 binding, subtype comparisons were repeated among HABs only (MSA-P, n = 6; MSA-C, n = 5).

Relative to controls, putaminal and pallidal SUVRs were higher in MSA-P (putamen: 1.09 ± 0.08, +19.2%, p = 0.003, δ = 0.89; pallidum: 1.14 ± 0.10, +18.4%, p = 0.002, δ = 0.93), with trends in MSA-C (putamen: 1.02 ± 0.11, +11.5%, p = 0.070, δ = 0.48; pallidum: 1.06 ± 0.09, +9.7%, p = 0.051, δ = 0.52; Fig. 2b). After covariate adjustment, both regions were significantly increased in each subtype (FDR-adjusted p: putamen, 0.033 [MSA-P] and 0.005 [MSA-C]; pallidum, 0.033 and 0.014).

**Figure 2.**
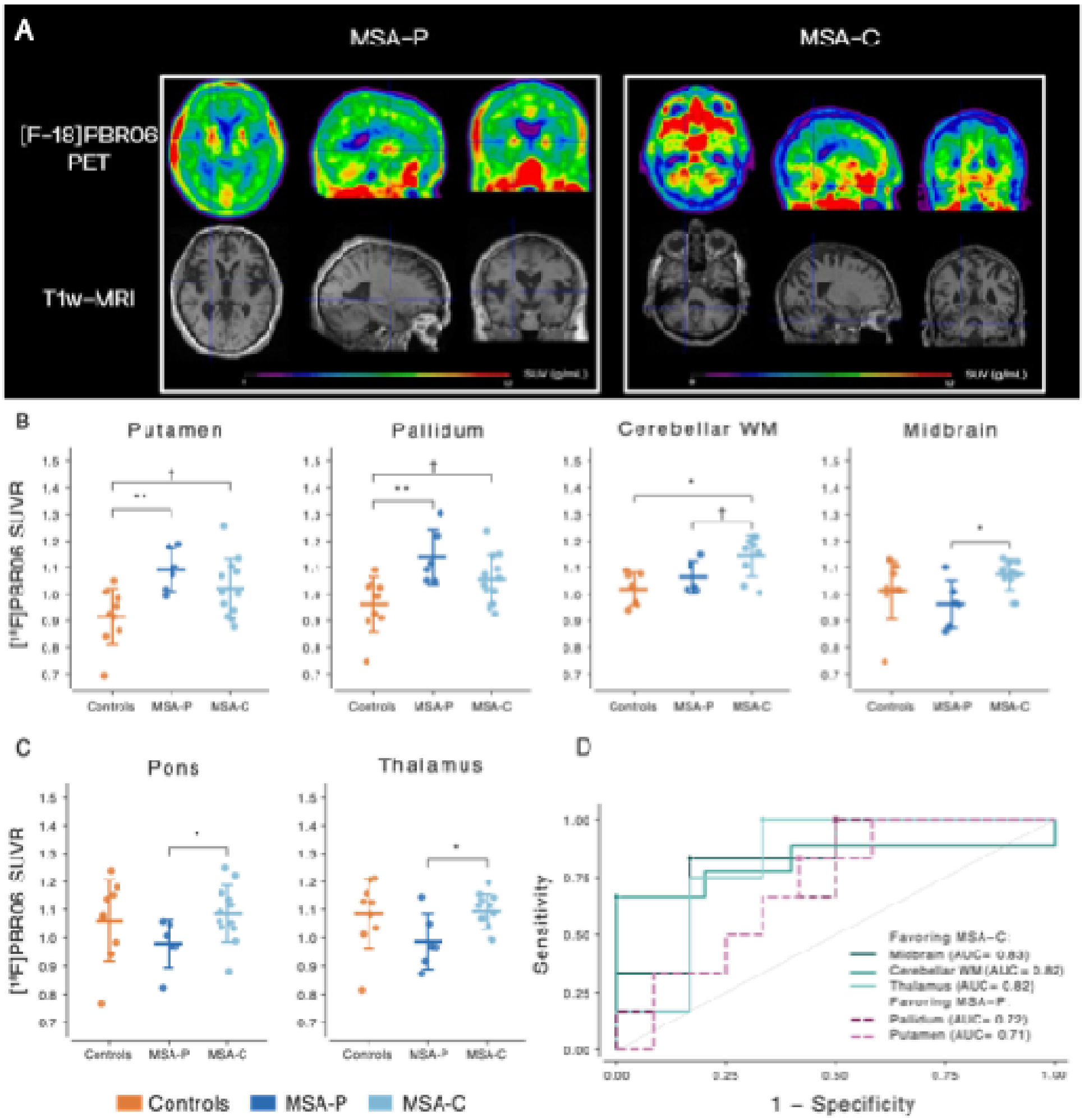
Regional [¹⁸F]PBR06 uptake in MSA subtypes. (A) Representative co-registered PET and MRI images illustrating the topographic distribution of [¹⁸F]PBR06 uptake in a participant with MSA with predominant cerebellar features (MSA-C) and a participant with predominant parkinsonism (MSA-P). (B–C) Dot plots (mean ± SD) comparing SUVRs across predefined regions of interest among controls, MSA-P, and MSA-C. (D) ROC curves for discrimination between MSA subtypes across regions showing differential uptake. ^†^p < 0.1; *p < 0.05; **p < 0.01.

MSA-C also demonstrated additional increased [¹⁸F]PBR06 uptake in the CWM (1.14 ± 0.08; +12.2%; p = 0.012, δ = 0.75) and the hippocampus (1.02 ± 0.05; +10.0%; p = 0.008, δ = 0.70), whereas MSA-P did not. In MSA-C, the hippocampal increase remained significant after adjustment for age, sex, and TSPO genotype (adjusted p = 0.005), with a trend in the CWM (adjusted p = 0.06).

In HAB-only analyses, putaminal and pallidal SUVRs were significantly higher than in HAB controls in both MSA-P (+13.2% and +14.2%; p = 0.030 and 0.017) and MSA-C (+15.7% and +14.0%; p = 0.032 and 0.016), as was CWM uptake in MSA-C (+15.0%; p = 0.016; Supplementary Table 4).

### MSA subtype-specific differences in [¹⁸F]PBR06 uptake

Direct comparisons between subtypes (Fig. 2a) revealed significantly greater [¹⁸F]PBR06 uptake in MSA-C than MSA-P in the midbrain (MSA-C: 1.07 ± 0.06 vs. MSA-P: 0.96 ± 0.09; +11.5%; p = 0.024, δ = 0.67; Fig. 2b), pons (1.09 ± 0.10 vs. 0.98 ± 0.09; +10.9%; p = 0.032, δ = 0.64; Fig. 2c), and thalamus (1.09 ± 0.06 vs. 0.99 ± 0.10; +10.8%; p = 0.032, δ = 0.64; Fig. 2c), with a similar trend toward higher CWM uptake in MSA-C (+7.5%; p = 0.06, δ = 0.64; Fig. 2b). Relative to controls, however, MSA-C values in these regions were similar or modestly higher, whereas MSA-P values were lower (Fig. 2b–c), indicating that these subtype differences reflected lower relative uptake in MSA-P rather than increased uptake in MSA-C. No significant subtype differences between MSA-P and MSA-C were observed in the basal ganglia (Fig. 2b).

ROC analysis comparing MSA clinical subtypes (Fig. 2d) showed strong discrimination favoring MSA-C for the midbrain (AUC = 0.83), CWM, pons, and thalamus (all AUC = 0.82), whereas putaminal and pallidal uptake showed more modest discrimination favoring MSA-P (AUC = 0.71 and 0.72, respectively). Midbrain [¹⁸F]PBR06 uptake provided the best overall subtype discrimination, with an optimal SUVR cutoff of 1.06 favoring MSA-C, yielding sensitivity of 0.83 and specificity of 0.83. Bootstrap 95% CI lower bounds for these four AUCs remained above 0.5 (0.53–0.61; Supplementary Table 3).

Restricted to HABs, subtype differences were of similar magnitude with preserved effect sizes despite the smaller sample (MSA-C, n = 5; MSA-P, n = 6): midbrain +11.0%, pons +13.1%, and thalamus +12.6% (δ = 0.67, p = 0.08 for each), and CWM +10.0% (δ = 0.90, p = 0.032; Supplementary Table 4).

### [¹⁸F]PBR06 uptake correlates with disease severity

In the MSA cohort, putaminal and pallidal [¹⁸F]PBR06 uptake showed moderate positive correlation with overall disease severity, measured by the total UMSARS score (ρ = 0.56 and 0.55, respectively, both p < 0.05; Fig. 3a). Putaminal uptake was also associated with patient-reported disability (UMSARS Part I: ρ = 0.52, p = 0.048; Fig. 3b), physician-rated motor impairment (UMSARS Part II: ρ = 0.57, p = 0.027; Fig. 3c), and ataxia severity (BARS: ρ = 0.66, p = 0.005; Fig. 3d). In MSA-C specifically, putaminal and pallidal uptake were associated with BARS scores (ρ = 0.72, p = 0.020; and ρ = 0.75, p = 0.013, respectively). After adjustment for age and TSPO genotype, putaminal uptake remained associated with BARS (partial ρ = 0.56, p = 0.04) but not significantly with UMSARS Part II (ρ = 0.52, p = 0.07), total (ρ = 0.41, p = 0.16), or Part I (ρ = 0.37, p = 0.21).

**Figure 3.**
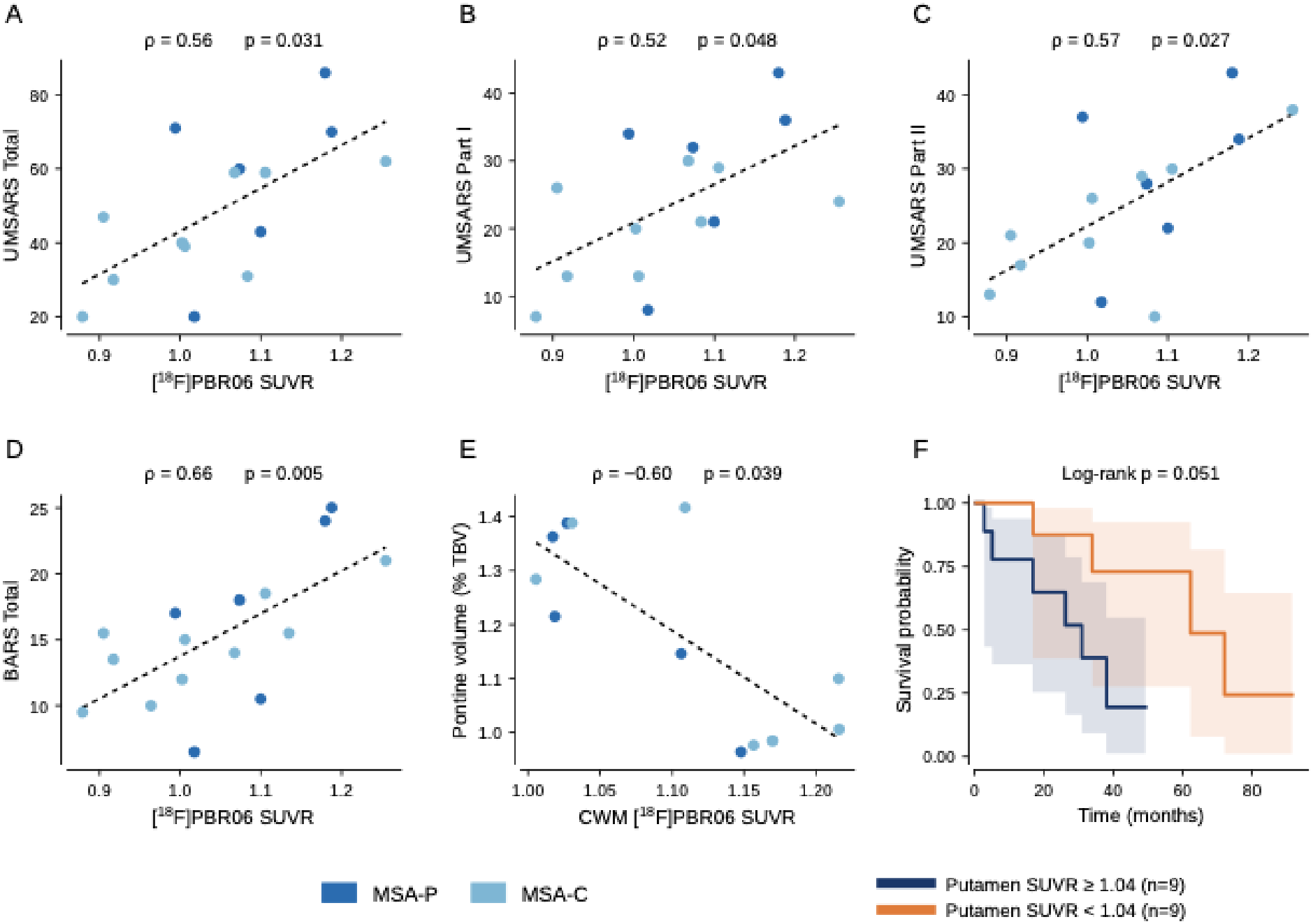
Associations between [¹⁸F]PBR06 uptake and clinical severity, regional volume, and survival in MSA. (A–D) Scatter plots illustrating Spearman rank correlations between putaminal SUVRs and total UMSARS score (A), UMSARS Part I (patient-reported disability; B), UMSARS Part II (physician-rated motor impairment; C), and total BARS score (D). (E) Scatter plot showing the inverse correlation between CWM [¹⁸F]PBR06 SUVRs and TBV-normalized pontine volume. (F) Kaplan–Meier survival curves stratified by median putaminal SUVR. UMSARS, Unified Multiple System Atrophy Rating Scale; BARS, Brief Ataxia Rating Scale; CWM, cerebellar white matter; SUVR, standardized uptake value ratio; TBV, total brain volume.

### [¹⁸F]PBR06 uptake and regional brain volumes

Participants with MSA (n = 15) had lower TBV than controls (n = 9; –10.5%, p = 0.014) and disproportionate reductions in TBV-normalized volumes of the pons (–21.5%), midbrain (–12.2%), medulla (–21.8%), putamen (–17.4%), thalamus (–7.7%), CWM (–18.8%), and total cortical and subcortical gray matter (all p < 0.05, FDR-adjusted); pontine, midbrain, medullary, putaminal, and subcortical gray matter reductions persisted after age adjustment (Supplementary Table 5).

Across MSA participants with both CWM SUVR and MRI (n = 12), CWM SUVR correlated negatively with pontine volume (ρ = –0.60, p = 0.039; Fig. 3e) and, at trend level, with CWM volume (ρ = –0.57, p = 0.055; p < 0.05 without normalization and with eTIV normalization). Putaminal and pallidal uptake correlated negatively with brain parenchymal fraction (TBV/eTIV; ρ = –0.55, p = 0.035, and ρ = –0.68, p = 0.005), but not with the corresponding regional volumes (Supplementary Table 5).

### Putaminal [¹⁸F]PBR06 uptake and survival in MSA

In unadjusted Cox models, higher putaminal uptake showed a trend toward shorter survival (hazard ratio [HR] 1.86 per 0.1 SUVR, 95% CI 0.97–3.55; p = 0.06). Pallidal uptake showed a weaker association (HR = 1.57, 95% CI 0.88–2.82; p = 0.13). Kaplan–Meier analysis stratified by median putaminal SUVR showed a similar trend (log-rank p = 0.051; Fig. 3f). After adjustment for age, sex, and TSPO genotype, the association was directionally consistent but not significant (HR = 1.69, 95% CI 0.60–4.79; p = 0.32; Supplementary Table 6).

## Discussion

In this exploratory study of the second-generation TSPO ligand [¹⁸F]PBR06, we observed regionally increased tracer uptake in MSA, most prominently in the basal ganglia. Putaminal and pallidal increases had large effect sizes, persisted after adjustment for age, sex, and TSPO genotype, and correlated with UMSARS and BARS scores. Increased CWM uptake was observed in unadjusted analyses, particularly in MSA-C. Subtypes differed in midbrain, pontine, and thalamic uptake, reflecting lower relative uptake in MSA-P, and several regions discriminated MSA from controls. CWM uptake correlated inversely with pontine volume and, at trend level, CWM volume, suggesting a relationship between glial-associated TSPO signal and olivopontocerebellar atrophy, and higher putaminal uptake showed a trend toward shorter survival. These are the first [^18^F]PBR06 PET data in MSA and relate regional TSPO signal to clinical severity, subtype-specific topography, atrophy, and, in exploratory analyses, survival.

Yacoubian et al. (2023) reported increased [¹⁸F]DPA-714 binding in cortical and subcortical regions in drug-naïve PD^33^. Jucaite et al. (2022) demonstrated elevated [¹¹C]PBR28 uptake in the basal ganglia and CWM in MSA^24^. In that cohort, regional binding distinguished MSA from PD^24^, an application we are investigating with [¹⁸F]PBR06. However, associations between TSPO signal and clinical severity or progression remain limited^34,35^.

Neuropathologic and preclinical studies provide a biologically plausible framework for interpreting our findings. In MSA, microgliosis and astrogliosis are prominent in vulnerable striatonigral and olivopontocerebellar systems and broadly parallel the regional distribution of α-synuclein pathology and neurodegeneration^36^. Human postmortem studies have shown that microglial burden correlates with glial cytoplasmic inclusion load in affected motor networks, suggesting that glial responses are closely linked to the core pathology of MSA^36,37^. Intracellular and extracellular α-synuclein species in MSA are highly immunogenic, as evidenced by clonally expanded cytotoxic CD8^+^ T cells that recognize α-synuclein in an HLA-dependent manner in patients with MSA^38^. This immune response may engage in a feed-forward loop with microglial responses, promoting neuronal injury and continued α-synuclein deposition and spread.

Several limitations should be considered. The modest sample size limited statistical power, particularly for subtype comparisons, and replication in larger cohorts will be important. Nonetheless, key regional differences showed moderate-to-large effect sizes and were concordant across ROI-based and voxel-wise analyses. Controls were younger than participants with MSA, and HABs were overrepresented in MSA-P relative to MSA-C. However, basal ganglia differences persisted after adjustment for age, sex, and TSPO genotype and in analyses restricted to older controls and HABs. Exclusion of LABs, standard for second-generation TSPO ligands, limits generalizability but is unlikely to bias group comparisons, as rs6971 genotype has not been associated with MSA.

SUVRs were derived from a static 60–90 min acquisition window using global normalization rather than full kinetic modeling with arterial input. This approach is more practical and better suited to clinical translation, although global normalization may attenuate regional differences in a disease with multifocal TSPO increases. Partial-volume correction was not applied, but increased uptake in atrophic regions runs counter to expected partial-volume effects. Segmentation challenges also limited cerebellar white matter analyses in a subset of scans, which may have attenuated PET–MRI correlations in this region. Finally, the cross-sectional design precludes inference about causality or the temporal dynamics of TSPO signal, although integrating clinical phenotyping with survival follow-up provides initial insight into its relationship with disease trajectory.

Interpreting these findings requires careful consideration of what TSPO PET measures. TSPO is expressed in microglia, astrocytes, and vascular endothelial cells, and PET cannot resolve its cellular source^17,39^. In humans, TSPO is expressed by both homeostatic and pro-inflammatory microglial phenotypes, and per-cell expression is not reliably higher in activated states39. Regional TSPO signal is therefore best interpreted as an aggregate measure of glial density, likely encompassing microglia and astrocytes in coexisting functional states, from homeostatic to pro-inflammatory and reparative; identifying which states predominate in affected regions matters for interpreting TSPO PET and for developing immunomodulatory therapies. At the same time, microglia likely contribute to MSA pathogenesis, as modulation of inflammatory responses in oligodendroglial α-synuclein models attenuates neuronal injury^11^.

Our ongoing work incorporates longitudinal imaging and parallel immune biomarkers to determine whether TSPO signal tracks disease progression and therapeutic response. Region-matched neuropathology and single-cell profiling, together with human glioneuronal systems and animal models of α-synuclein pathology, may clarify the cell types and states contributing to regional TSPO signal^25^. In summary, [¹⁸F]PBR06 PET identifies regionally increased TSPO signal in neuroanatomical circuits affected in MSA and relates this signal to clinical severity, structural degeneration, and, in exploratory analyses, survival. These findings support TSPO PET as a biomarker of glial-associated pathology in MSA and underscore the need for tracers capable of resolving microglial functional states.

## Acknowledgments

We are deeply grateful to the study participants for their participation. We also gratefully acknowledge the contributions of the staff of the Biomedical Imaging Research Core and PET technologists in the Division of Nuclear Medicine and Molecular Imaging, Department of Radiology at Brigham and Women’s Hospital.

## Authors’ roles

1. Research Project: A. Conception, B. Organization, C. Execution; (2) Statistical Analysis: A. Design, B. Execution, C. Review and Critique; (3) Manuscript Preparation: A. Writing of the First Draft, B. Review and Critique.

D.R.: 1A, 1B, 1C, 2A, 2B, 3A

S.C.: 1A, 1B, 1C, 2A, 2B, 3A

A.N.: 1A, 1C, 3B

N.H.: 1C, 3B

H.P.: 1C, 3B

E.R.: 1C, 3B

S.D.: 1C, 3B

G.S.Y.: 1C, 2C, 3B

J.K.: 1C, 3B

A.W.: 1A, 1C, 3B

A.P.: 1A, 1C, 3B

H.L.W.: 1A, 3B

V.K.: 1A, 2A, 2C, 3A, 3B

T.S.: 1A, 2A, 2C, 3A, 3B

