## Supplementary Material for "Region-Specific [^18^F]PBR06 TSPO PET Signal in Multiple System Atrophy Is Associated with Clinical Severity and Brain Atrophy"

**Contents**

Supplementary Methods

Supplementary Table 1. Individual-level clinical characteristics and regional [^18^F]PBR06 SUVRs

Supplementary Table 2. Sensitivity analyses of regional [^18^F]PBR06 SUVR differences between MSA and controls

Supplementary Table 3. ROC analyses of regional [^18^F]PBR06 SUVRs

Supplementary Table 4. Clinical characteristics of MSA subtypes and HAB-only subtype comparisons

Supplementary Table 5. Regional MRI volumes and PET–MRI correlations across volume normalization methods

Supplementary Table 6. Cox proportional hazards models of survival

**Supplementary Methods**

Sensitivity analyses. Differences in putaminal, pallidal, hippocampal, and CWM SUVRs between MSA and controls were re-estimated after (i) restricting controls to those aged ≥45 years, (ii) excluding the control with the lowest regional SUVRs (participant 25), (iii) restricting the MSA group to probable MSA, and (iv) restricting both groups to high-affinity binders (HABs). Each restriction was applied separately. Group differences were tested with the two-sided Mann–Whitney U test and summarized with Cliff’s δ; ANCOVA models included age, sex, and TSPO genotype, with genotype omitted from HAB-only models. Because all participants with MSA-P were HABs, subtype comparisons with controls and between subtypes were repeated in HABs only.

ROC analyses. Optimal thresholds were defined by the Youden index. 95% confidence intervals for the area under the curve (AUC) were obtained from 2,000 bootstrap resamples drawn separately within each group.

MRI volume normalization. Regional FreeSurfer volumes were analyzed unnormalized, normalized to estimated total intracranial volume (eTIV; correcting for head size), and normalized to total brain volume (TBV; FreeSurfer BrainSegVolNotVent). TBV normalization expresses each regional volume relative to the participant’s own brain volume and therefore captures atrophy disproportionate to global volume loss; TBV-normalized values are reported in the main text. Because controls were younger than participants with MSA, group differences were also estimated by linear regression of regional volume on group, adjusted for TBV and age at PET, with the percent difference calculated as the group coefficient divided by the control mean. Group differences in unnormalized and normalized volumes were tested with the Mann–Whitney U test. Within each method, Benjamini–Hochberg false discovery rate (FDR) correction was applied across the 10 regions shown. Global atrophy was indexed by brain parenchymal fraction (TBV/eTIV). Associations of regional SUVRs with regional volumes and with brain parenchymal fraction were assessed with Spearman’s rank correlation.

Survival analyses. Survival was measured from PET to death, with censoring at last clinical contact. Cox proportional hazards models estimated the hazard ratio per 0.1-unit increase in SUVR, unadjusted and adjusted for age, sex, and TSPO genotype. Kaplan–Meier curves were compared by median split of putaminal SUVR using the log-rank test.

**Supplementary Table 1. Individual-level clinical characteristics and regional [^18^F]PBR06 SUVRs**

**A. Clinical characteristics**

| **ID** | **Group** | **Age, y** | **Sex** | **TSPO** | **Certainty** | **Duration, y** | **UMSARS I** | **UMSARS II** | **UMSARS total** | **BARS** | **Vital status^a^** | **Autopsy-confirmed MSA** |
| --- | --- | --- | --- | --- | --- | --- | --- | --- | --- | --- | --- | --- |
| 1 | MSA-C | 63 | F | MAB | Probable | 3 | 13 | 17 | 30 | 13.5 | Deceased | Yes |
| 2 | MSA-C | 51 | F | HAB | Probable | 1 | 20 | 20 | 40 | 12 | Deceased | Yes |
| 3 | MSA-C | 73 | F | MAB | Probable | 2 | 7 | 13 | 20 | 9.5 | Alive | — |
| 4 | MSA-C | 60 | F | MAB | Probable | 9 | 26 | 21 | 47 | 15.5 | Deceased | Yes |
| 5 | MSA-P | 75 | M | HAB | Probable | 7 | 43 | 43 | 86 | 24 | Deceased | Yes |
| 6 | MSA-P | 58 | M | HAB | Probable | 5 | 36 | 34 | 70 | 25 | Deceased | — |
| 7 | MSA-P | 70 | M | HAB | Probable | 6 | 21 | 22 | 43 | 10.5 | Deceased | Yes |
| 8 | MSA-C | 79 | M | HAB | Probable | 2 | 24 | 38 | 62 | 21 | Deceased | — |
| 9 | MSA-C | 56 | F | MAB | Probable | 3 | — | — | — | 10 | Unknown | — |
| 10 | MSA-C | 70 | F | MAB | Probable | 2 | 13 | 26 | 39 | 15 | Alive | — |
| 11 | MSA-P | 61 | M | HAB | Probable | 3 | 32 | 28 | 60 | 18 | Deceased | — |
| 12 | MSA-P | 63 | M | HAB | Possible | 2 | 8 | 12 | 20 | 6.5 | Alive | — |
| 13 | MSA-P | 82 | F | HAB | Probable | 4 | 34 | 37 | 71 | 17 | Deceased | Yes |
| 14 | MSA-C | 79 | M | HAB | Possible | 7 | 21 | 10 | 31 | — | Alive | — |
| 15 | MSA-C | 48 | F | HAB | Probable | 2 | 29 | 30 | 59 | 18.5 | Unknown | — |
| 16 | MSA-C | 66 | M | MAB | Possible | 2 | — | — | — | — | Alive | — |
| 17 | MSA-C | 56 | M | MAB | Probable | 4 | 30 | 29 | 59 | 14 | Deceased | — |
| 18 | MSA-C | 79 | M | HAB | Probable | 4 | — | — | — | 15.5 | Alive | — |
| 19 | Control | 25 | M | MAB | NA | NA | NA | NA | NA | NA | NA | NA |
| 20 | Control | 45 | F | HAB | NA | NA | NA | NA | NA | NA | NA | NA |
| 21 | Control | 60 | M | MAB | NA | NA | NA | NA | NA | NA | NA | NA |
| 22 | Control | 25 | F | HAB | NA | NA | NA | NA | NA | NA | NA | NA |
| 23 | Control | 34 | F | MAB | NA | NA | NA | NA | NA | NA | NA | NA |
| 24 | Control | 32 | M | HAB | NA | NA | NA | NA | NA | NA | NA | NA |
| 25 | Control | 69 | M | MAB | NA | NA | NA | NA | NA | NA | NA | NA |
| 26 | Control | 65 | M | HAB | NA | NA | NA | NA | NA | NA | NA | NA |
| 27 | Control | 48 | M | HAB | NA | NA | NA | NA | NA | NA | NA | NA |

**B. Regional SUVRs**

| **ID** | **Group** | **Putamen** | **Pallidum** | **Caudate** | **Hippocampus** | **Thalamus** | **Midbrain** | **Pons** | **CWM^b^** | **PCL** |
| --- | --- | --- | --- | --- | --- | --- | --- | --- | --- | --- |
| **Participants with MSA** | | | | | | | | | | |
| 1 | MSA-C | 0.92 | 0.95 | 0.78 | 1.06 | 1.07 | 1.12 | 1.25 | 1.20 | 0.90 |
| 2 | MSA-C | 1.00 | 1.06 | 0.77 | 0.98 | 1.09 | 1.07 | 1.22 | — | 1.06 |
| 3 | MSA-C | 0.88 | 0.93 | 0.73 | 0.90 | 1.00 | 0.96 | 1.05 | 1.01 | 0.97 |
| 4 | MSA-C | 0.90 | 0.96 | 0.77 | 0.98 | 1.04 | 1.06 | 0.88 | — | 1.15 |
| 5 | MSA-P | 1.18 | 1.12 | 0.87 | 0.92 | 0.92 | 0.88 | 1.01 | 1.11 | 0.99 |
| 6 | MSA-P | 1.19 | 1.31 | 0.51 | 0.91 | 0.97 | 0.96 | 0.97 | — | 1.10 |
| 7 | MSA-P | 1.10 | 1.22 | 0.54 | 1.02 | 0.97 | 0.97 | 0.97 | 1.15 | 1.20 |
| 8 | MSA-C | 1.25 | 1.24 | 0.72 | 1.01 | 1.13 | 1.06 | 1.16 | 1.22 | 0.83 |
| 9 | MSA-C | 0.96 | 1.02 | 0.75 | 1.04 | 1.07 | 1.09 | 1.04 | — | 0.96 |
| 10 | MSA-C | 1.01 | 1.07 | 0.87 | 1.05 | 1.16 | 1.13 | 1.09 | 1.22 | 0.92 |
| 11 | MSA-P | 1.07 | 1.05 | 0.57 | 1.02 | 1.05 | 1.01 | 1.05 | 1.02 | 0.89 |
| 12 | MSA-P | 1.02 | 1.05 | 0.81 | 1.02 | 1.15 | 1.10 | 1.06 | 1.03 | 1.03 |
| 13 | MSA-P | 0.99 | 1.09 | 0.47 | 0.81 | 0.87 | 0.86 | 0.82 | 1.02 | 1.09 |
| 14 | MSA-C | 1.08 | 1.09 | 0.59 | 1.02 | 0.99 | 0.96 | 1.03 | 1.11 | 0.83 |
| 15 | MSA-C | 1.11 | 1.14 | 0.79 | 1.04 | 1.20 | 1.12 | 1.13 | 1.17 | 1.05 |
| 16 | MSA-C | 0.94 | 1.01 | 0.77 | 1.07 | 1.12 | 1.08 | 1.12 | 1.03 | 1.10 |
| 17 | MSA-C | 1.07 | 1.04 | 0.72 | 1.04 | 1.11 | 1.09 | 1.06 | 1.16 | 1.16 |
| 18 | MSA-C | 1.13 | 1.15 | 0.71 | 0.99 | 1.14 | 1.12 | 0.99 | 1.19 | 0.97 |
| **Controls** | | | | | | | | | | |
| 19 | Control | 0.93 | 1.03 | 0.86 | 0.99 | 1.16 | 1.13 | 1.14 | — | 1.11 |
| 20 | Control | 0.87 | 0.91 | 0.79 | 0.92 | 1.03 | 1.01 | 1.18 | 1.03 | 1.10 |
| 21 | Control | 0.95 | 0.99 | 0.79 | 0.95 | 1.12 | 1.10 | 1.15 | 1.08 | 1.18 |
| 22 | Control | 0.92 | 0.93 | 0.72 | 0.94 | 1.08 | 1.02 | 0.94 | 0.96 | 1.08 |
| 23 | Control | 0.84 | 0.90 | 0.78 | 0.93 | 1.01 | 1.00 | 1.08 | 0.97 | 1.11 |
| 24 | Control | 1.01 | 1.03 | 0.79 | 0.96 | 1.13 | 1.02 | 1.07 | 1.07 | 0.95 |
| 25 | Control | 0.69 | 0.75 | 0.58 | 0.63 | 0.81 | 0.75 | 0.76 | — | 0.66 |
| 26 | Control | 0.98 | 1.03 | 0.75 | 1.02 | 1.21 | 1.02 | 0.98 | 0.94 | 0.96 |
| 27 | Control | 1.05 | 1.09 | 0.90 | 0.98 | 1.21 | 1.08 | 1.24 | 1.09 | 0.96 |

Age is age at PET. Disease duration is time from motor symptom onset to PET. Diagnostic certainty was assigned according to the second consensus criteria (Gilman et al., 2008). SUVRs were globally normalized and averaged across hemispheres. ^a^At last clinical contact. ^b^CWM values are missing where segmentation was not reliable. MSA, multiple system atrophy; MSA-C, MSA with predominant cerebellar ataxia; MSA-P, MSA with predominant parkinsonism; HAB, high-affinity binder; MAB, mixed-affinity binder; CWM, cerebellar white matter; SUVR, standardized uptake value ratio; UMSARS, Unified Multiple System Atrophy Rating Scale; BARS, Brief Ataxia Rating Scale; PCL, paracentral lobule; NA, not applicable; —, not available.

**Supplementary Table 2. Sensitivity analyses of regional [^18^F]PBR06 SUVR differences between MSA and controls**

| **Region** | **n (MSA/HC)** | **MSA, mean ± SD** | **Controls, mean ± SD** | **Difference, %** | **p (Mann–Whitney)** | **Cliff’s δ** | **p (ANCOVA)^a^** |
| --- | --- | --- | --- | --- | --- | --- | --- |
| **Main analysis** | | | | | | | |
| Putamen | 18/9 | 1.05 ± 0.11 | 0.92 ± 0.11 | +14.1 | 0.011 | 0.62 | <0.001 |
| Pallidum | 18/9 | 1.08 ± 0.10 | 0.96 ± 0.10 | +12.6 | 0.007 | 0.65 | 0.001 |
| Hippocampus | 18/9 | 0.99 ± 0.07 | 0.92 ± 0.11 | +7.6 | 0.037 | 0.51 | 0.003 |
| CWM | 14/7 | 1.11 ± 0.08 | 1.02 ± 0.06 | +9.4 | 0.031 | 0.59 | 0.095 |
| **Controls aged ≥45 years** | | | | | | | |
| Putamen | 18/5 | 1.05 ± 0.11 | 0.91 ± 0.14 | +14.9 | 0.046 | 0.60 | 0.001 |
| Pallidum | 18/5 | 1.08 ± 0.10 | 0.95 ± 0.13 | +13.5 | 0.046 | 0.60 | 0.003 |
| Hippocampus | 18/5 | 0.99 ± 0.07 | 0.90 ± 0.15 | +10.6 | 0.080 | 0.53 | 0.011 |
| CWM | 14/4 | 1.11 ± 0.08 | 1.03 ± 0.07 | +7.8 | 0.192 | 0.46 | 0.140 |
| **Excluding the control with the lowest SUVRs (participant 25)** | | | | | | | |
| Putamen | 18/8 | 1.05 ± 0.11 | 0.94 ± 0.07 | +10.7 | 0.022 | 0.57 | 0.005 |
| Pallidum | 18/8 | 1.08 ± 0.10 | 0.99 ± 0.07 | +9.6 | 0.013 | 0.61 | 0.016 |
| Hippocampus | 18/8 | 0.99 ± 0.07 | 0.96 ± 0.03 | +3.4 | 0.080 | 0.44 | 0.051 |
| CWM | 14/7 | 1.11 ± 0.08 | 1.02 ± 0.06 | +9.4 | 0.031 | 0.59 | 0.095 |
| **Probable MSA only** | | | | | | | |
| Putamen | 15/9 | 1.05 ± 0.11 | 0.92 ± 0.11 | +14.8 | 0.014 | 0.61 | <0.001 |
| Pallidum | 15/9 | 1.09 ± 0.11 | 0.96 ± 0.10 | +13.2 | 0.009 | 0.66 | <0.001 |
| Hippocampus | 15/9 | 0.98 ± 0.07 | 0.92 ± 0.11 | +6.6 | 0.107 | 0.41 | 0.010 |
| CWM | 11/7 | 1.13 ± 0.08 | 1.02 ± 0.06 | +11.0 | 0.015 | 0.69 | 0.035 |
| **HABs only (MSA and controls)** | | | | | | | |
| Putamen | 11/5 | 1.10 ± 0.08 | 0.96 ± 0.07 | +14.3 | 0.009 | 0.82 | 0.019 |
| Pallidum | 11/5 | 1.14 ± 0.08 | 1.00 ± 0.08 | +14.1 | 0.003 | 0.89 | 0.036 |
| Hippocampus | 11/5 | 0.98 ± 0.07 | 0.96 ± 0.04 | +1.4 | 0.320 | 0.35 | 0.345 |
| CWM | 9/5 | 1.11 ± 0.08 | 1.02 ± 0.07 | +9.1 | 0.083 | 0.60 | 0.146 |

Each restriction was applied separately. Controls aged ≥45 years: n = 5 (mean age 57.4 years). Excluding the control with the lowest SUVRs: n = 8 (participant 25 has no CWM value, so CWM results are unchanged). p-values are unadjusted for multiple comparisons. ^a^Adjusted for age, sex, and TSPO genotype; genotype omitted in HAB-only analyses. HC, healthy controls; MSA, multiple system atrophy; MSA-C, MSA with predominant cerebellar ataxia; MSA-P, MSA with predominant parkinsonism; HAB, high-affinity binder; MAB, mixed-affinity binder; CWM, cerebellar white matter; SUVR, standardized uptake value ratio.

**Supplementary Table 3. ROC analyses of regional [^18^F]PBR06 SUVRs**

| **Region** | **n** | **AUC (95% CI)** | **Optimal threshold** | **Sensitivity** | **Specificity** |
| --- | --- | --- | --- | --- | --- |
| **MSA vs controls** | | | | | |
| Pallidum | 18/9 | 0.83 (0.64–0.96) | 1.04 | 0.72 | 0.89 |
| Putamen | 18/9 | 0.81 (0.62–0.95) | 1.07 | 0.50 | 1.00 |
| CWM | 14/7 | 0.80 (0.57–0.96) | 1.11 | 0.64 | 1.00 |
| Hippocampus | 18/9 | 0.75 (0.56–0.92) | 1.02 | 0.56 | 1.00 |
| **MSA-C vs MSA-P (higher SUVR favors MSA-C)** | | | | | |
| Midbrain | 12/6 | 0.83 (0.58–1.00) | 1.06 | 0.83 | 0.83 |
| CWM | 9/5 | 0.82 (0.58–1.00) | 1.16 | 0.67 | 1.00 |
| Pons | 12/6 | 0.82 (0.61–0.99) | 1.06 | 0.58 | 1.00 |
| Thalamus | 12/6 | 0.82 (0.53–1.00) | 0.99 | 1.00 | 0.67 |
| **MSA-P vs MSA-C (higher SUVR favors MSA-P)** | | | | | |
| Putamen | 6/12 | 0.71 (0.44–0.93) | 1.02 | 0.83 | 0.58 |
| Pallidum | 6/12 | 0.72 (0.46–0.92) | 1.05 | 1.00 | 0.50 |

Optimal thresholds were determined by the Youden index. 95% CIs were derived from 2,000 bootstrap resamples. ROC, receiver operating characteristic; AUC, area under the curve; MSA, multiple system atrophy; MSA-C, MSA with predominant cerebellar ataxia; MSA-P, MSA with predominant parkinsonism; HAB, high-affinity binder; MAB, mixed-affinity binder; CWM, cerebellar white matter; SUVR, standardized uptake value ratio.

**Supplementary Table 4. Clinical characteristics of MSA subtypes and HAB-only subtype comparisons**

**A. Clinical characteristics by subtype**

| **Characteristic** | **MSA-P (n = 6)** | **MSA-C (n = 12)** | **p** |
| --- | --- | --- | --- |
| Age at PET, years | 68.2 ± 9.2 | 65.0 ± 11.1 | 0.541 |
| Disease duration since motor onset, years | 4.5 ± 1.9 | 3.4 ± 2.4 | 0.196 |
| UMSARS total | 58.3 ± 23.5 (n = 6) | 43.0 ± 14.8 (n = 9) | 0.125 |
| UMSARS Part I | 29.0 ± 12.5 (n = 6) | 20.3 ± 7.9 (n = 9) | 0.098 |
| UMSARS Part II | 29.3 ± 11.2 (n = 6) | 22.7 ± 8.9 (n = 9) | 0.272 |
| BARS total | 16.8 ± 7.3 (n = 6) | 14.4 ± 3.5 (n = 10) | 0.416 |
| Sex, female/male | 1/5 | 7/5 | 0.152 |
| TSPO genotype, HAB/MAB | 6/0 | 5/7 | 0.038 |
| Diagnostic certainty, probable/possible | 5/1 | 10/2 | 1.00 |

Values are mean ± SD or counts. Continuous variables were compared with the Mann–Whitney U test and categorical variables with Fisher’s exact test. UMSARS, Unified Multiple System Atrophy Rating Scale; BARS, Brief Ataxia Rating Scale; MSA, multiple system atrophy; MSA-C, MSA with predominant cerebellar ataxia; MSA-P, MSA with predominant parkinsonism; HAB, high-affinity binder; MAB, mixed-affinity binder; CWM, cerebellar white matter; SUVR, standardized uptake value ratio.

**B. Regional SUVR comparisons restricted to HABs**

| **Region** | **n** | **Group 1, mean ± SD** | **Group 2, mean ± SD** | **Difference, %** | **p** | **Cliff’s δ** |
| --- | --- | --- | --- | --- | --- | --- |
| **MSA-P vs HAB controls** | | | | | | |
| Putamen | 6/5 | 1.09 ± 0.08 | 0.96 ± 0.07 | +13.2 | 0.030 | 0.80 |
| Pallidum | 6/5 | 1.14 ± 0.10 | 1.00 ± 0.08 | +14.2 | 0.017 | 0.87 |
| Hippocampus | 6/5 | 0.95 ± 0.09 | 0.96 ± 0.04 | –1.3 | 1.00 | 0.00 |
| CWM | 5/5 | 1.06 ± 0.06 | 1.02 ± 0.07 | +4.5 | 0.548 | 0.28 |
| **HAB MSA-C vs HAB controls** | | | | | | |
| Putamen | 5/5 | 1.12 ± 0.09 | 0.96 ± 0.07 | +15.7 | 0.032 | 0.84 |
| Pallidum | 5/5 | 1.14 ± 0.07 | 1.00 ± 0.08 | +14.0 | 0.016 | 0.92 |
| Hippocampus | 5/5 | 1.01 ± 0.02 | 0.96 ± 0.04 | +4.7 | 0.056 | 0.76 |
| CWM | 4/5 | 1.17 ± 0.05 | 1.02 ± 0.07 | +15.0 | 0.016 | 1.00 |
| **HAB MSA-C vs MSA-P** | | | | | | |
| Midbrain | 5/6 | 1.07 ± 0.06 | 0.96 ± 0.09 | +11.0 | 0.082 | 0.67 |
| Pons | 5/6 | 1.11 ± 0.10 | 0.98 ± 0.09 | +13.1 | 0.082 | 0.67 |
| Thalamus | 5/6 | 1.11 ± 0.08 | 0.99 ± 0.10 | +12.6 | 0.082 | 0.67 |
| CWM | 4/5 | 1.17 ± 0.05 | 1.06 ± 0.06 | +10.0 | 0.032 | 0.90 |
| Putamen | 5/6 | 1.12 ± 0.09 | 1.09 ± 0.08 | +2.2 | 0.662 | 0.20 |
| Pallidum | 5/6 | 1.14 ± 0.07 | 1.14 ± 0.10 | –0.2 | 0.662 | 0.20 |

Group 1 is listed first in each comparison label; differences are relative to group 2. All participants with MSA-P were HABs. p-values are from two-sided Mann–Whitney U tests, unadjusted for multiple comparisons.

**Supplementary Table 5. Regional MRI volumes and PET–MRI correlations across volume normalization methods**

**A. Regional volumes in MSA (n = 15) and controls (n = 9)**

| **Region** | **MSA, cm³** | **Controls, cm³** | **Unnormalized, % (q)** | **eTIV-normalized, % (q)** | **TBV-normalized, % (q)*** | **Regression (TBV + age), % (q)** |
| --- | --- | --- | --- | --- | --- | --- |
| Pons | 11.73 ± 2.88 | 16.54 ± 2.03 | –29.1 (0.001) | –28.1 (0.003) | –21.5 (0.017) | –30.3 (<0.001) |
| Midbrain | 5.33 ± 0.63 | 6.76 ± 0.57 | –21.1 (0.001) | –19.9 (<0.001) | –12.2 (0.017) | –20.9 (<0.001) |
| Medulla | 3.39 ± 0.50 | 4.85 ± 0.45 | –30.2 (<0.001) | –29.0 (<0.001) | –21.8 (0.005) | –34.5 (<0.001) |
| Putamen | 7.53 ± 1.05 | 10.16 ± 0.88 | –25.9 (<0.001) | –24.4 (<0.001) | –17.4 (0.005) | –18.4 (0.004) |
| Pallidum | 3.52 ± 0.55 | 4.15 ± 0.39 | –15.1 (0.023) | –13.7 (0.017) | –5.5 (0.210) | –9.9 (0.147) |
| Thalamus | 13.37 ± 1.12 | 16.31 ± 2.16 | –18.0 (0.002) | –15.9 (0.003) | –7.7 (0.029) | –3.6 (0.317) |
| Hippocampus | 7.60 ± 0.76 | 8.94 ± 0.80 | –15.0 (0.002) | –13.0 (0.016) | –4.9 (0.169) | –6.8 (0.147) |
| Cerebellar white matter | 21.79 ± 6.09 | 29.72 ± 2.19 | –26.7 (0.008) | –25.2 (0.009) | –18.8 (0.029) | –22.3 (0.052) |
| Total cortical gray matter | 425.36 ± 41.30 | 502.82 ± 57.69 | –15.4 (0.003) | –13.5 (<0.001) | –5.2 (0.017) | –2.6 (0.274) |
| Subcortical gray matter | 51.05 ± 3.97 | 61.70 ± 5.34 | –17.3 (<0.001) | –15.4 (<0.001) | –7.4 (0.017) | –8.6 (0.009) |

Volumes are mean ± SD (unnormalized). Values are percent difference in MSA relative to controls, with q-values (Benjamini–Hochberg FDR-adjusted across the regions shown, within each method) from Mann–Whitney U tests or, for the regression model, from the group term. *Reported in the main text. eTIV did not differ between groups (–1.8%, p = 0.72), whereas TBV was 10.5% lower in MSA (p = 0.014) and brain parenchymal fraction (TBV/eTIV) was 8.6% lower (0.680 ± 0.044 vs 0.744 ± 0.028; p = 0.003). Pontine, midbrain, medullary, putaminal, and subcortical gray matter reductions were significant with all four approaches; thalamic and total cortical gray matter reductions were not significant after adjustment for age, the CWM reduction was at trend level after age adjustment (q = 0.052), and pallidal and hippocampal reductions were not significant after TBV normalization.

**B. Spearman correlations between regional SUVR and regional volume**

| **PET region** | **MRI region** | **n** | **MSA: unnormalized, ρ (p)** | **MSA: eTIV-normalized, ρ (p)** | **MSA: TBV-normalized, ρ (p)*** | **n** | **Controls: unnormalized, ρ (p)** | **Controls: eTIV-normalized, ρ (p)** | **Controls: TBV-normalized, ρ (p)** |
| --- | --- | --- | --- | --- | --- | --- | --- | --- | --- |
| CWM | CWM | 12 | –0.61 (0.036) | –0.59 (0.045) | –0.57 (0.055) | 7 | –0.64 (0.119) | –0.64 (0.119) | –0.54 (0.215) |
| CWM | Pons | 12 | –0.62 (0.033) | –0.70 (0.011) | –0.60 (0.039) | 7 | –0.46 (0.294) | –0.43 (0.337) | –0.43 (0.337) |
| Putamen | Putamen | 15 | –0.27 (0.328) | –0.54 (0.040) | –0.22 (0.428) | 9 | –0.27 (0.488) | –0.40 (0.286) | –0.23 (0.546) |
| Pallidum | Pallidum | 15 | –0.14 (0.612) | –0.36 (0.187) | –0.23 (0.413) | 9 | –0.15 (0.700) | –0.40 (0.286) | –0.35 (0.356) |
| Hippocampus | Hippocampus | 15 | 0.40 (0.136) | 0.47 (0.076) | 0.49 (0.062) | 9 | –0.17 (0.668) | –0.50 (0.170) | –0.48 (0.187) |
| Thalamus | Thalamus | 15 | 0.04 (0.899) | 0.29 (0.302) | 0.19 (0.508) | 9 | 0.15 (0.700) | 0.03 (0.932) | 0.13 (0.732) |
| Midbrain | Midbrain | 15 | –0.14 (0.630) | 0.35 (0.201) | –0.07 (0.791) | 9 | –0.27 (0.488) | –0.25 (0.516) | –0.30 (0.433) |
| Pons | Pons | 15 | –0.10 (0.723) | –0.06 (0.840) | 0.01 (0.970) | 9 | –0.48 (0.187) | –0.42 (0.265) | –0.53 (0.139) |

**C. Spearman correlations between regional SUVR and brain parenchymal fraction (TBV/eTIV)**

| **PET region** | **n** | **MSA, ρ (p)** | **n** | **Controls, ρ (p)** |
| --- | --- | --- | --- | --- |
| Putamen | 15 | –0.55 (0.035) | 9 | –0.42 (0.265) |
| Pallidum | 15 | –0.68 (0.005) | 9 | –0.22 (0.576) |
| CWM | 12 | –0.17 (0.602) | 7 | –0.46 (0.294) |

p-values are unadjusted. *Reported in the main text. eTIV, estimated total intracranial volume; TBV, total brain volume; FDR, false discovery rate; MSA, multiple system atrophy; MSA-C, MSA with predominant cerebellar ataxia; MSA-P, MSA with predominant parkinsonism; HAB, high-affinity binder; MAB, mixed-affinity binder; CWM, cerebellar white matter; SUVR, standardized uptake value ratio.

**Supplementary Table 6. Cox proportional hazards models of survival**

| **Region** | **Model** | **HR per 0.1 SUVR (95% CI)** | **p (Cox)** | **p (log-rank)^a^** |
| --- | --- | --- | --- | --- |
| **All MSA (n = 18; 10 deaths)** | | | | |
| Putamen | Unadjusted | 1.86 (0.97–3.55) | 0.062 | 0.051 |
| Putamen | Adjusted | 1.69 (0.60–4.79) | 0.320 | — |
| Pallidum | Unadjusted | 1.57 (0.88–2.82) | 0.129 | — |
| Pallidum | Adjusted | 1.09 (0.48–2.48) | 0.844 | — |

Cox proportional hazards models of time from PET to death, with censoring at last clinical contact. Adjusted models include age, sex, and TSPO genotype. ^a^Kaplan–Meier comparison by median split of putaminal SUVR. HR, hazard ratio; MSA, multiple system atrophy; MSA-C, MSA with predominant cerebellar ataxia; MSA-P, MSA with predominant parkinsonism; HAB, high-affinity binder; MAB, mixed-affinity binder; CWM, cerebellar white matter; SUVR, standardized uptake value ratio.
